# Characterising High-Cost, High-Need Adults in Indonesia’s National Health Insurance Programme: A Nationally Weighted Analysis of 2024 Claims

**DOI:** 10.64898/2026.12.17.26370730

**Authors:** Alvin Johan, Valentinus Brian Johan, Muhammad Hashfi Prabhaswara, Audrey Natalia, William Djauhari, Jeslyn Tengkawan, Eric Daniel Tenda

## Abstract

**Background:** A minority of patients drives a disproportionate share of health-system spending, yet high-cost, high-need (HCHN) patients within Indonesia’s JKN, the world’s largest single-payer scheme, remain poorly characterized. We quantified cost concentration and derived internally-validated HCHN segments to inform precision population-health strategy.

**Methods:** Retrospective analysis of the 2024 BPJS Regular Sample, a nationally weighted approximately 1% sample. All adult records (aged 18 years or older; n=2,057,665) in the membership file were included. Annual per-person cost summed BPJS-verified hospital and non-capitation payments; prospectively-paid primary-care capitation was excluded. HCHN combined top-5% cost (unweighted sample threshold, Rp 3,105,700 [US$196] per year) with clinical need (at least two chronic conditions, active cancer, or chronic kidney disease). Cost concentration used Lorenz curves and Gini coefficients, reported survey-weighted as primary with unweighted sensitivity. HCHN patients (n=28,606) were segmented by k-prototypes using 15 clinical and utilization variables; 30-day readmission and in-year mortality were described after clustering. Candidate solutions (k = 2–8) were compared using Calinski-Harabasz and silhouette indices, and stability was assessed by 500-resample bootstrap Jaccard similarity.

**Results:** After survey weighting, the highest-spending 5% of all adult membership records accounted for 93.2% of measured expenditure (87.0% unweighted, weighted Gini 0.969). In a sensitivity analysis excluding records of deaths before 2024 and records flagged as duplicates, and retaining adults with active status, a death in 2024 or recorded service use in 2024, this share was 82.5%. Weighted measured expenditure (Rp 118.98 trillion; US$7.50 billion) equalled 67.6% of BPJS’s reported national outlay (context only; see Section 3.1). HCHN patients (1.04% weighted prevalence; 95% CI 1.01–1.07) consumed 39.6% (95% CI 38.5–40.7) of measured spending. The corresponding HCHN spending share was 37.4% in the restricted cohort. Although k = 2 had the highest Calinski–Harabasz index and mean silhouette width, we selected k = 3 for clinical interpretability. The three-cluster solution showed a mean bootstrap Jaccard similarity of 0.91 and an adjusted Rand index of 0.97 compared with k-means. The three segments were a lower-complexity majority (60.9%), cardiometabolic multimorbidity (31.7%), and catastrophic high-cost utilizers (7.5%; mean Rp 90.7 million [US$5,720]; 30-day readmission in 68% of those with an eligible discharge; Jaccard 0.96, never dissolved). The catastrophic k = 3 segment (0.10% of sample adults) consumed 13.5% of weighted measured spending, and its CKD subset (0.06% of sample adults) consumed 8.4% on a patient-attributable basis. Separately, the exploratory k = 5 solution identified a dialysis-enriched segment (82% with a haemodialysis claim) with low mortality and repeated encounters during 2024.

**Conclusion:** Hospital and non-capitation primary-care expenditure was concentrated among a small proportion of adult JKN membership records. The highest-cost segment included many adults with recorded CKD. Longitudinal studies could assess whether these patterns persist and identify which admissions may be preventable.

## 1. Introduction

A small proportion of patients consistently accounts for a disproportionate share of healthcare expenditure across healthcare systems.^1,2^ These patients are common targets for care-management programs because they account for a large share of healthcare utilization and costs. However, healthcare expenditure alone does not necessarily reflect healthcare need. High costs may result from an isolated catastrophic illness, appropriate intensive treatment, or persistent chronic clinical complexity, each requiring different health system responses. Identifying patients whose high expenditure reflects ongoing healthcare needs rather than one-time costly events is therefore an essential first step in developing targeted interventions.^3^

The concept of high-cost, high-need (HCHN) patients was introduced to distinguish individuals with persistent healthcare needs from those experiencing isolated episodes of expensive care. Patients in whom high expenditure coincides with substantial clinical need are commonly termed high-cost, high-need (HCHN) patients.^4^ Although there is no universally accepted definition of HCHN, most frameworks seek to identify patients whose high costs are driven by ongoing clinical complexity rather than transient events.^3–5^ Because care-management interventions are primarily directed toward patients with long-term healthcare needs, HCHN definitions commonly emphasize chronic clinical complexity. However, HCHN patients are heterogeneous. Previous studies have identified substantial differences in multimorbidity, healthcare utilization, mortality, and long-term care needs within HCHN populations, suggesting that interventions effective for one subgroup may not be appropriate for another.^1,6,7^

Population segmentation is one approach to addressing this heterogeneity. Diagnosis alone often fails to distinguish patients with markedly different healthcare needs, while patients with different diagnoses may share similar patterns of clinical complexity and healthcare utilization. Rather than grouping patients by disease, population segmentation groups patients according to shared patterns of illness and healthcare use.^8–10^ Studies from several high-income countries have shown that this approach can identify clinically distinct HCHN subgroups with different patterns of healthcare utilization and outcomes.^1,7^ Whether similar approaches can identify meaningful HCHN subgroups in low- and middle-income healthcare systems remains uncertain.

Indonesia is an informative setting for studying HCHN populations. Jaminan Kesehatan Nasional (JKN), administered by BPJS, is the world’s largest single-payer health insurance system and covers almost the entire Indonesian population. As of 30 June 2024, JKN membership had reached 273.5 million people, equivalent to 96.8% of the national population, approaching the 98% target of the 2020-2024 National Medium-Term Development Plan (RPJMN). Its nationally representative administrative claims database allows healthcare expenditure and service utilization to be examined at the population level. Previous studies using BPJS data have mainly focused on individual diseases, referral pathways, healthcare utilization, or condition-specific costs.^11,12^ However, little is known about how healthcare expenditure is distributed across the population or whether routinely collected claims data can identify clinically meaningful HCHN subgroups. To our knowledge, no nationally representative study has integrated expenditure concentration, an operational definition of HCHN based on persistent chronic clinical need, and internally validated population segmentation within a single analytical framework.

This study aimed to characterize healthcare expenditure concentration and describe the clinical heterogeneity of high-cost, high-need adults in Indonesia’s national health insurance system using nationally representative administrative claims data.

## 2. Methods

### 2.1 Data source

This cross-sectional study used the nationally representative 2024 BPJS sample dataset. BPJS administers Jaminan Kesehatan Nasional (JKN), Indonesia’s national health insurance program, which covers almost the entire Indonesian population. This dataset contains a de-identified, nationally weighted sample of approximately 1% of JKN members.^12^ The dataset comprises five files: (i) membership, (ii) primary-care capitation visits, (iii) secondary/tertiary hospital claims, (iv) non-capitation primary-care services, and (v) secondary diagnoses. Person-level linkage uses the de-identified member’s participant ID present in all files except secondary diagnoses, which carries only the claim key; secondary diagnoses were therefore attached to patients by chaining secondary diagnoses to secondary/tertiary hospital claims and then to the member’s participant ID.

### 2.2 Study population and measurement of healthcare expenditure

The cohort comprised all adults aged 18 years or older on 31 December 2024, derived from the recorded date of birth, yielding N=2,057,665 adults. The membership file is a longitudinal sample that also retains members who entered the sample in earlier years; it includes 72,150 adults with a recorded death before 2024 and 671,410 adults whose membership status at extraction was not active (including 211,908 with missing status and 69,183 flagged as duplicate records). Following our original analysis plan, all adults were retained; sensitivity analyses excluding these members are reported in Table S11. Population-level shares therefore describe enrolled adult records rather than adults actively covered in 2024. Annual per-person cost was defined as the sum of BPJS-verified hospital payments and verified non-capitation primary-care payments. Verified reimbursement amounts were used because they represent actual payments made by BPJS rather than submitted claims. Costs are reported in nominal 2024 Rupiah; no inflation adjustment was applied. US dollar equivalents (shown in brackets for key figures) use the 2024 World Bank average official exchange rate of Rp 15,857 per US$1 (World Development Indicators, PA.NUS.FCRF). Individual-level capitation payments were not available in the BPJS sample database and were therefore excluded from the expenditure calculation. A consequence, disclosed throughout, is that adults who used only capitation-funded primary care have a computed cost of zero in the system; after appropriate zero-filling of non-utilizers, 1,777,593 adults (86.4% of the sample) incurred zero hospital or non-capitation cost; of these, 414,624 had used only capitation-funded primary care, 1,362,966 had no recorded use in 2024, and 3 had hospital or non-capitation claims with zero verified payment.

### 2.3 Operational definition of HCHN

There is no universally accepted definition of HCHN patients; previous studies have used cost, utilisation, chronic disease burden, or composite criteria.^3,5^ We defined HCHN patients as those in the top 5% of annual cost who also met a high clinical need criterion, namely at least two chronic conditions or active cancer or chronic kidney disease (CKD). The top 5% comprised the 102,884 adults with the highest annual cost (threshold Rp 3,105,700 [US$196]); 22 adults had a cost equal to the threshold, of whom 16 were included after ordering by participant identifier. CKD and cancer were included regardless of multimorbidity because both conditions frequently require long-term care and are associated with sustained healthcare utilization and expenditure.^13,14^

Because BPJS claims did not contain direct measures of functional limitation, frailty, or social and behavioural complexity, our criterion should be interpreted as a study-specific proxy rather than a universally validated definition of high clinical need. Intersecting the two filters was intended to reduce the inclusion of high-cost patients without recorded evidence of chronic or complex clinical need; the single-year data could not establish persistence or recurrence.

### 2.4 Statistical analysis

National sampling weights provided by BPJS were applied to estimate population-level healthcare expenditure and patient characteristics (see 2.6). Both weighted and unweighted estimates are reported. Healthcare expenditure concentration was summarized using Lorenz curves, Gini coefficients, and the proportions of total healthcare expenditure attributable to the highest-spending 1%, 5%, and 10% of adults.^15^ A sensitivity analysis restricted to the 280,072 utilizers was done to determine the effect of non-utilizers (Figure 1). Survey-weighted estimates are reported as the primary population figures, with unweighted estimates reported alongside as sensitivity. 95% confidence intervals for weighted prevalence and spending shares were obtained by Taylor linearisation using the weights only, because strata and primary sampling units were not available.

**Figure 1.**
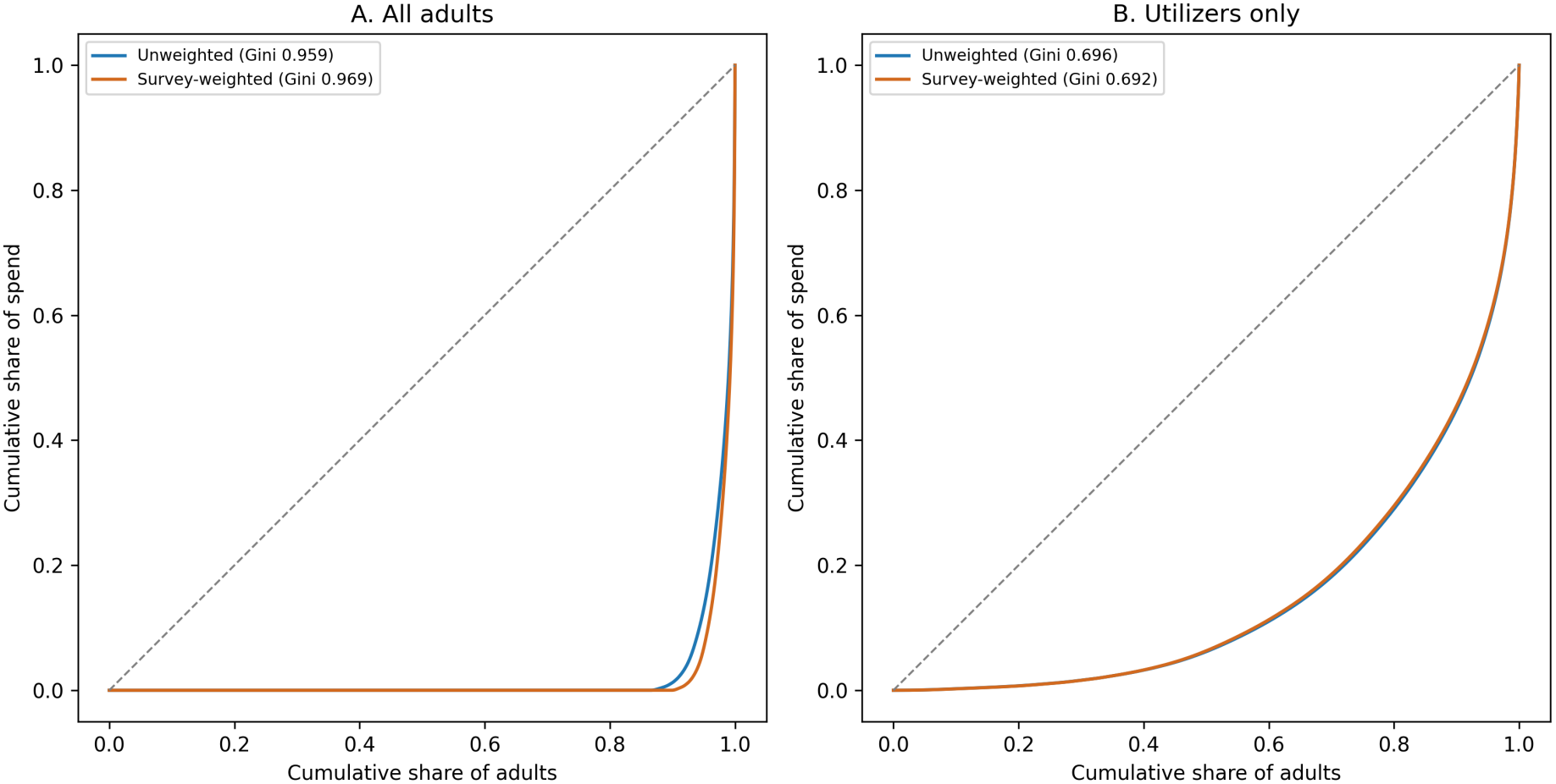
Lorenz curves – all adults vs adults with positive expenditure. Unweighted and survey-weighted curves are shown in both panels. (A) All adults — the curves remain near the horizontal axis until about 86% (unweighted) to 90% (weighted) of adults, who had no recorded hospital or non-capitation expenditure (non-users and capitation-only primary-care users), and then rise steeply. (B) Restricted to the 280,072 adults with positive expenditure — concentration persists (top 10% = 55.0% of spend unweighted; 54.5% weighted). Dashed line = perfect equality.

Segmentation was performed on the HCHN subset only (n=28,606) using five standardized continuous features (age, number of chronic conditions, encounters, inpatient stays, and cost) and ten binary chronic-condition indicators (Section 2.5). Thirty-day readmission and in-year mortality were not used as clustering inputs and were described after clustering. The primary algorithm was k-prototypes, which is designed for mixed data by combining squared Euclidean distance for standardized continuous features with simple-matching dissimilarity for categorical variables (prespecified weight λ = 0.5).^8^ Each reported solution was the best of 100 (k = 3) or 200 (k = 5) random starts. K-means, which is theoretically improper for binary flags, was retained only as a robustness check. Candidate solutions with k = 2–8 were compared using the Calinski-Harabasz index and mean silhouette width, both computed with the k-prototypes distance (silhouette on a random subsample of 6,000 patients) (Table S10).^9^ Internal validation (cluster stability) was assessed using 500 bootstrap resamples and cluster-wise Jaccard similarity, with each original cluster restricted to the patients drawn into the resample and compared with its most similar cluster in the resampled solution; a cluster was considered dissolved when Jaccard was below 0.5 (Table S12).^10^ Mean Jaccard similarity above 0.85 was interpreted as indicating high cluster stability.^16^ Concordance between k-prototypes and k-means, and with the original 17-variable specification that included readmission and mortality, was quantified with the adjusted Rand index (ARI).^17^ All analyses were performed in Python 3.10 (pandas 2.3, NumPy 2.2 and Matplotlib 3.10). The batch k-prototypes algorithm was implemented directly, with randomly selected distinct patients as initial prototypes; random seeds were fixed throughout (12345 for bootstrap resampling and silhouette subsampling).

### 2.5 Clinical indicators

Comorbidities were derived from three-digit ICD-10 codes recorded on primary and secondary diagnoses during 2024, using an ever-coded definition for diabetes, hypertension, ischaemic heart disease, heart failure, stroke, CKD, chronic obstructive pulmonary disease, cancer, tuberculosis, and liver disease. Inpatient stays were identified as claims with a length of stay of at least one day; all such claims carried the inpatient (RITL) service-level code. Overlapping stays, and stays beginning on the day of a previous discharge or the day after a discharge with referral status, were merged into one episode. Thirty-day readmission was defined at the patient level as at least one inpatient episode beginning 1–30 days after discharge from a previous episode, among patients with at least one eligible index discharge (on or before 1 December 2024 and not ending in in-hospital death). All-cause readmissions were counted. Mortality was taken from the recorded year of death, which is available only at year resolution; time-to-event analysis was therefore not attempted.

### 2.6 Weighting convention

Survey weights were applied to all population-level quantities (prevalence, cost concentration, Gini, and spend shares), for which weighted estimates are primary and unweighted are sensitivity. For the concentration analysis, the top 5% was defined using survey weights. For HCHN eligibility, the top 5% was defined by ranking the unweighted sample. Two quantities were deliberately kept unweighted: the segmentation machinery (above) and the HCHN cost threshold, which was defined on the unweighted sample for transparency (a weighted top-5% threshold of Rp 2,045,500 [US$129] yields n = 33,729, 17.9% more than the unweighted definition, with weighted prevalence 1.22% and a weighted spending share of 40.5% versus 39.6%). The weights sum to 246 million adults, whereas BPJS’s own 30 June 2024 figures (273.5 million members at 96.8% coverage, of whom roughly 30% are children) imply an adult JKN population of about 190–195 million. The excess reflects deceased and inactive members retained in the membership file (Section 2.2 and Table S11); weighted national patient counts are therefore not reported.

### 2.7 External comparison and attribution

The weighted expenditure estimates were compared with BPJS’s reported total 2024 national health-service expenditure of Rp 176.11 trillion (US$11.11 billion). Because the national figure covers all ages and payment components not captured here, this comparison provides context only and is not a validation of the survey weights.^11^ Disease-group costs are reported as patient-attributable (all spending by patients carrying a diagnosis), not disease-attributable (spending coded to that diagnosis); the two answer different questions and are not directly comparable.

## 3 Results

### 3.1 Cost concentration

In the weighted analysis, 89.8% of adult membership records had no recorded hospital or non-capitation primary-care payments, reflecting both non-use and the exclusion of capitation. The highest-spending 1%, 5%, and 10% of all adult membership records accounted for 54.1%, 93.2%, and approximately 100.0% of measured hospital and non-capitation primary-care expenditure, respectively (Gini 0.969), compared with 48.9%, 87.0%, and 98.8% in the unweighted analysis (Gini 0.959) (Figure 1). In the restricted sensitivity cohort (Table S11, cohort D), the weighted top-5% share was 82.5%. Because only about 10% of weighted adult records had any measured expenditure, the top 5% of all adult records corresponds to roughly half of those with positive expenditure. When adults with positive expenditure (n = 280,072) were ranked separately, the highest-spending 1%, 5%, and 10% accounted for 19.0%, 41.4%, and 54.5% of expenditure, respectively (Table 1). Comparison with international estimates is limited because studies differ in population and in the cost components captured.^1^ HCHN patients incurred substantially higher mean annual cost than non-HCHN adults with positive measured expenditure in every age group, with the largest gap in the young (Rp 24.5M vs 2.9M [US$1,545 vs US$183] at age 18–44) narrowing with age (Rp 13.1M vs 5.3M [US$826 vs US$334] at age ≥85). Finally, the weighted aggregate expenditure estimate of Rp 118.98 trillion (US$7.50 billion) was equivalent to 67.6% of BPJS’s reported national outlay.^11^ Because the national figure also covers children and capitation, this comparison provides context only.

**Table 1.**
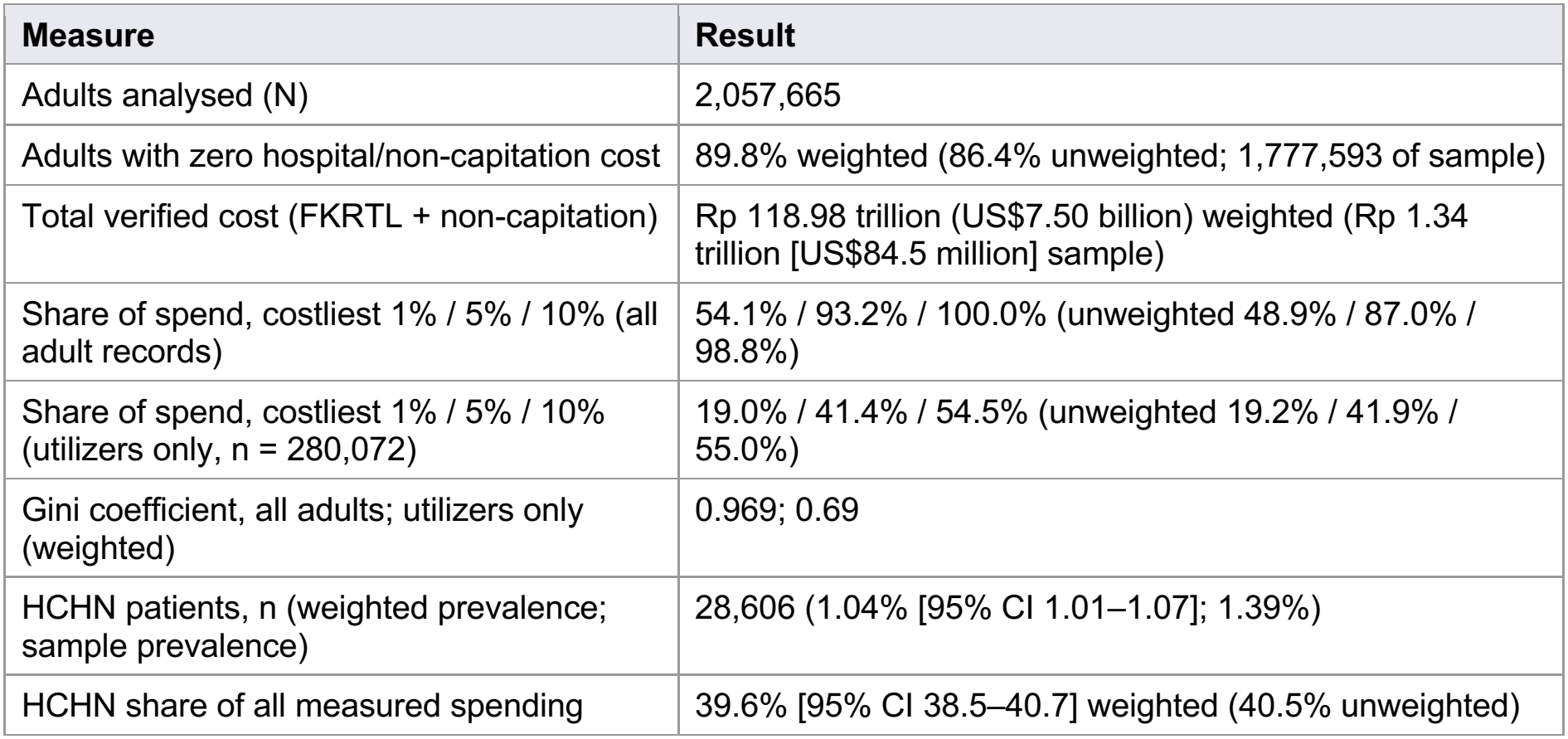
Cost concentration among JKN adults, 2024 (survey-weighted primary; unweighted in parentheses).

### 3.2 The HCHN population

Of 102,884 high-cost adults, 28,606 also met the need criterion and were classified as HCHN. Every HCHN patient is a utilizer (minimum cost Rp 3,105,700 [US$196]), representing 10.2% of the 280,072 cost-incurring utilizers (Figure 2 and Tables S1–S2 in the Supplementary Material).

**Figure 2.**
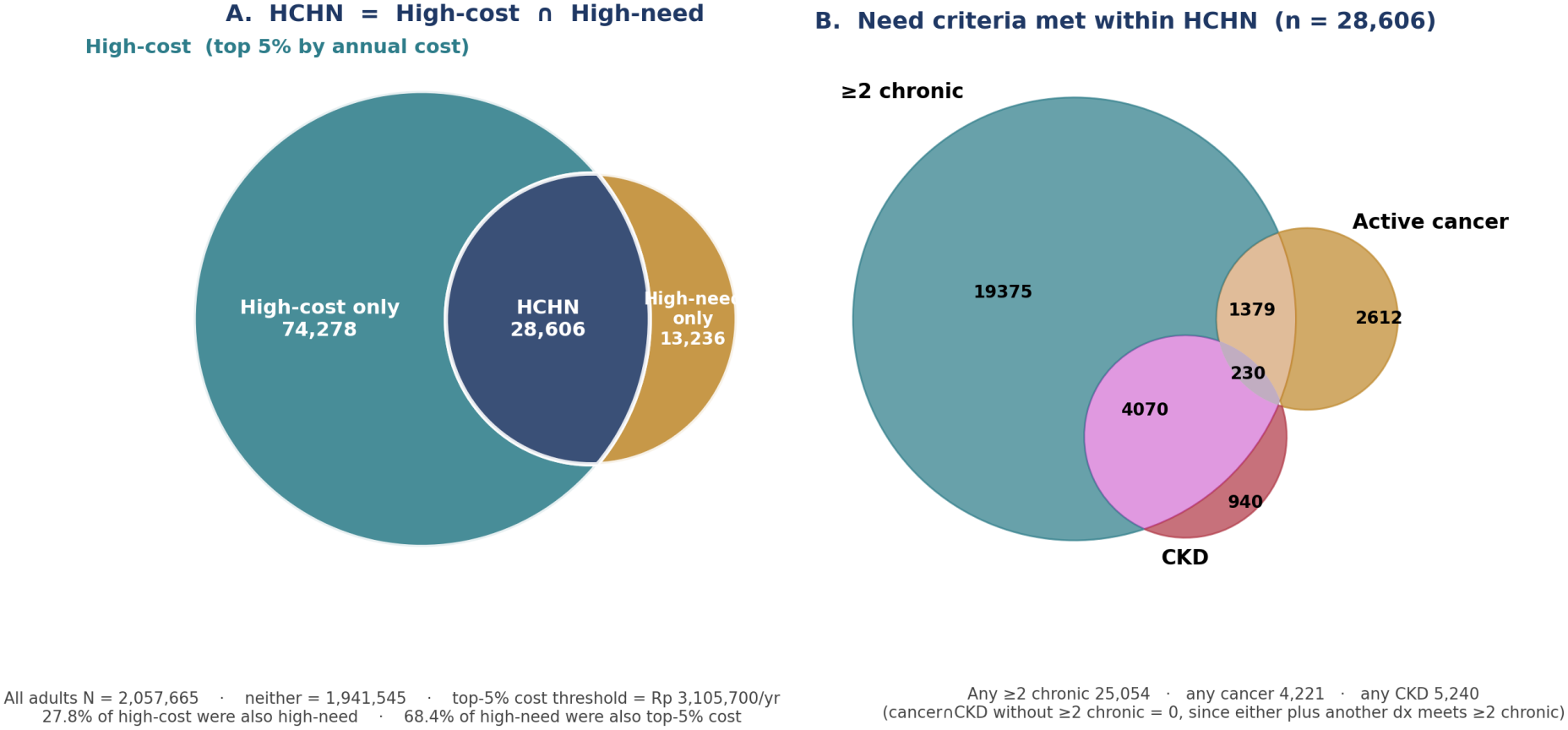
HCHN cohort derivation. (A) HCHN as the intersection of high-cost and high-need; the need filter removes 74,278 high-cost adults who did not meet the high-need criteria, while 13,236 high-need adults fall below the cost threshold. (B) distribution of the need criteria met by HCHN patients.

HCHN patients numbered 28,606 (1.04% weighted prevalence, 95% CI 1.01–1.07; 1.39% of the sample) and consumed 39.6% (95% CI 38.5–40.7) of all measured spending survey-weighted (40.5% unweighted). The 74,278 high-cost adults without a recorded high-need condition accounted for 47.2% of weighted measured spending (46.4% unweighted), with a lower mean annual cost (Rp 8.3 million [US$523] versus Rp 18.9 million [US$1,192]), younger age (mean 43 years) and a higher proportion of women (64%) than HCHN patients (Table S9). Within HCHN, 5,495 of 20,493 patients with an eligible inpatient discharge (26.8%) had at least one 30-day readmission; their mean annual cost was Rp 38.1 million (US$2,403) versus Rp 15.3 million (US$965) for the 14,998 patients with an eligible discharge who were not readmitted (8,113 HCHN patients had no eligible discharge). This comparison is descriptive and does not imply that readmission caused the higher cost. HCHN patients who died in 2024 (13%) accounted for 20.3% of measured expenditure within the HCHN group (Rp 29.5 million [US$1,860] versus Rp 17.4 million [US$1,097] for survivors). The available data did not establish how closely these expenditures preceded death.

### 3.3 Primary segmentation (k = 3)

A three-segment solution was selected as the primary solution (Table 2). Among candidate solutions, k = 2 had higher Calinski-Harabasz and silhouette values (Table S10); k = 3 was retained because it separated a clinically distinct catastrophic segment while remaining stable (mean bootstrap Jaccard 0.91) and largely reproduced by k-means (ARI 0.97). The segments were: a lower-complexity majority (60.9%; mean cost Rp 12.3 million [US$776], median 7.9 million); a cardiometabolic multimorbid segment (31.7%; 3.4 chronic conditions; hypertension 85%, diabetes 65%, heart failure 39%; mean Rp 14.8 million [US$933]); and a catastrophic high-cost segment (7.5%; 67 encounters and 4.3 inpatient stays per year; mean Rp 90.7 million [US$5,720], median 88.5 million). Described after clustering, 67.7% of catastrophic patients with an eligible discharge had a 30-day readmission (1,211/1,789) and 19.3% died in 2024. The catastrophic segment was the most stable k = 3 cluster (Jaccard 0.964; not dissolved in any of 500 resamples). This segment, 0.10% of adults in the sample (0.07% weighted), consumed 13.5% of weighted measured spending (14.5% unweighted). Within this segment, adults with recorded CKD (0.06% of sample adults; 85 encounters per year) accounted for 8.4% of weighted measured adult expenditure (Rp 10.0 trillion [US$631 million]; 9.3% unweighted); this estimate includes care for all conditions in this subgroup. Including readmission and mortality as clustering inputs, as in our original specification, gave a similar partition (ARI 0.92; 2,123 of 2,168 catastrophic patients retained; Table S13). Cluster profiles are presented in Figure 3. Detailed demographic, facility, diagnosis, and infection profiles of the catastrophic segment are reported in Tables S3–S6 in the Supplementary Material.

**Figure 3.**
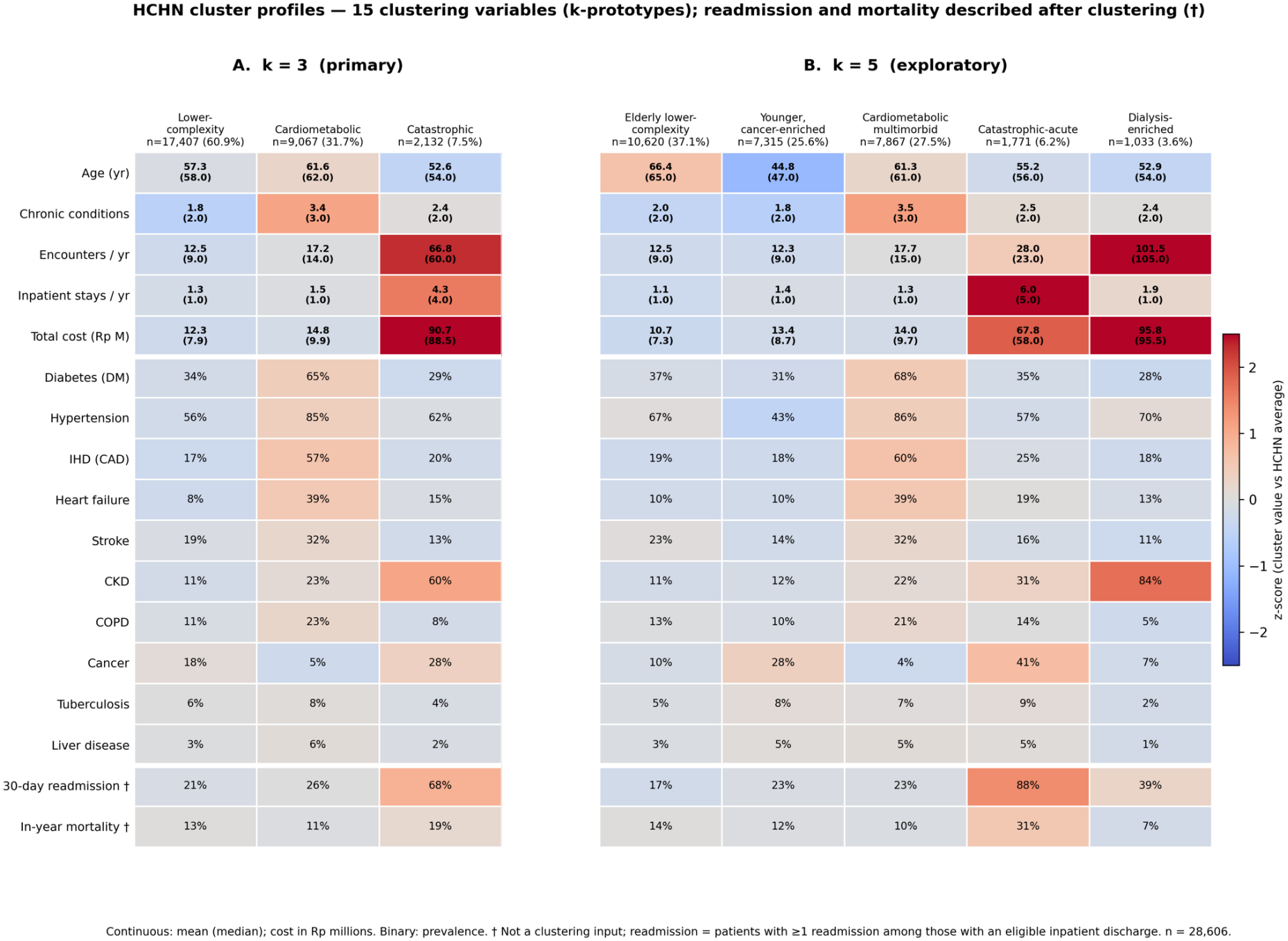
Cluster profiles of high-cost, high-need (HCHN) patients in the JKN scheme across 15 clustering variables, with 30-day readmission and in-year mortality described after clustering. (A) Primary three-cluster solution (k = 3); (B) exploratory five-cluster solution (k = 5). Cell colour encodes the standardized cluster value (z-score relative to the HCHN cohort; blue = below and red = above the HCHN average), on an identical scale in both panels. Printed values: for continuous variables, the mean with the median in parentheses; for binary variables, the prevalence (%). Cost is expressed per patient per year in Rupiah millions (Rp M). Readmission is the proportion of patients with at least one 30-day readmission among those with an eligible inpatient discharge. † Not a clustering input. Clusters are ordered left to right by ascending mean annual cost; cluster sizes (n, % of HCHN) are shown in each column header. Abbreviations: HCHN, high-cost high-need; JKN, Jaminan Kesehatan Nasional; IHD/CAD, ischaemic heart disease / coronary artery disease; CKD, chronic kidney disease; COPD, chronic obstructive pulmonary disease; DM, diabetes mellitus.

**Table 2.** Internal validation and robustness of the final 15-variable k-prototypes solutions.

| **Criterion** | **k = 3 (primary)** | **k = 5 (exploratory)** |
|---|---|---|
| Calinski-Harabasz index | 7,427 | 6,655 |
| Mean silhouette width | 0.194 | 0.178 |
| Mean bootstrap Jaccard (B = 500) | 0.911 | 0.932 |
| Weakest cluster (Jaccard) | 0.877 (cardiometabolic) | 0.903 (catastrophic-acute) |
| Cluster dissolutions (J < 0.5), range across clusters | 0–28 / 500 | 0–20 / 500 |
| Concordance with k-means (ARI) | 0.966 | 0.883 |
| Random starts reaching the best solution | 40/100 | 64/200 |

*Calinski-Harabasz and silhouette computed with the k-prototypes distance (z-scored continuous variables plus 0.5 × binary mismatches); silhouette on a random subsample of 6,000 patients. Among k = 2–8, k = 2 had the highest Calinski-Harabasz index (8,318) and silhouette width (0.50) (Table S10); k = 3 was retained as the primary solution for clinical interpretability. All k = 3 clusters had mean Jaccard ≥ 0.85; the cardiometabolic cluster dissolved in 28 of 500 resamples (Table S12). Internal validation is unweighted, consistent with the unweighted segmentation.*

### 3.4 Exploratory refinement (k = 5)

A five-segment solution was clinically informative (Figure 3) but had lower Calinski-Harabasz, silhouette, and k-means agreement than k = 3 (Table 2) and is reported as exploratory. It separated a dialysis-enriched segment (3.6%; mean Rp 95.8 million [US$6,042]; 102 encounters per year; CKD 84%; 82% with at least one dialysis-procedure claim [INA-CBG N-3-15-0]; mortality 6.7%) from a catastrophic-acute segment (6.2%; 6.0 inpatient stays per year; 30-day readmission in 88.3% of patients with an eligible discharge; mortality 31.0%), two clinically distinct high-cost phenotypes that were not separated in the k = 3 solution. Both were stable (mean Jaccard 0.949 and 0.903). Additional characteristics of the catastrophic-acute phenotype are reported in Tables S7–S8 in the Supplementary Material.

### 3.5 Patient-attributable versus disease-attributable spending

BPJS reported kidney-failure spending of Rp 2.76 trillion (US$174 million) in 2024. This figure and our weighted estimate of Rp 10.0 trillion (US$631 million) for adults with recorded CKD in the catastrophic k = 3 segment measure different quantities: the official figure counts spending classified under kidney failure, whereas our estimate counts all spending by patients with a recorded CKD diagnosis, including care for other conditions. The two estimates should therefore not be compared directly.

## 4 Discussion

### 4.1 Principal findings

Measured hospital and non-capitation spending in Indonesia’s JKN was highly concentrated, with and without survey weighting, and concentration persisted among adults with positive expenditure (among whom the top 10% accounted for about 55% of spending). The primary k = 3 solution identifies a high-cost catastrophic segment with a substantial CKD-associated burden, while the exploratory k = 5 solution separately identifies a dialysis-enriched phenotype with very high cost, repeated encounters during 2024, and low mortality. The large cardiometabolic multimorbid segment (hypertension 85%, diabetes 65%) may represent an important population for prospective prevention, although longitudinal analyses are required to establish progression between phenotypes.

### 4.2 Comparison with existing literature

The finding that a small minority accounts for most spending is consistent with a large international literature on high-cost patients. Our all-adult concentration estimates are higher than many published estimates, partly by design: excluding prospectively-paid capitation assigns zero measured cost to adults who used only capitation-funded primary care, which we address through the analysis restricted to adults with positive expenditure. The segmentation approach follows established data-driven population-segmentation methods, and the clinical phenotypes recovered (a low-complexity majority, a cardiometabolic multimorbid group, and a small catastrophic group dominated by renal and oncological disease) are clinically face-valid and align with segments reported in other single-payer and integrated-care settings.

### 4.3 Health-system implications

Four potential implications warrant consideration. First, preventing or delaying progression to dialysis may be a high-priority strategy: systematic screening for CKD (eGFR and albuminuria) in the diabetic and hypertensive population already visible in primary-care data, guideline-based nephroprotection (including RAAS blockade and SGLT2 inhibitors), and expansion of peritoneal dialysis and transplantation. Second, transitional care merits evaluation in this population: 26.8% of HCHN patients with an eligible discharge (and 88.3% of the catastrophic-acute cluster) had at least one all-cause readmission within 30 days (Figure 3), although an all-cause measure cannot identify which readmissions were preventable. Risk-stratified transitional care programmes have been associated with lower rehospitalization rates in randomized trials and systematic reviews of transitional care interventions.^18,19^ Third, a shift from retrospective identification to a prospective, risk-prediction model. Fourth, segment-specific care pathways rather than one-size-fits-all disease management^20^, including early palliative-care integration framed explicitly as improving appropriateness of care rather than as rationing.^21,22^

### 4.4 Strengths and limitations

Strengths include population-scale coverage, internal validation by 500-resample bootstrap, agreement between two clustering algorithms, and a contextual comparison of weighted expenditure with the national expenditure total. This study has several limitations. We excluded capitation from the analysis; therefore, concentration figures describe hospital and non-capitation spending only. The design is cross-sectional and descriptive, not causal. Inpatient status is a length-of-stay proxy, mortality is available only at year resolution, and readmission is all-cause. Claims coding is subject to under-coding and reimbursement-driven coding, so claims are not equivalent to clinical reality.^12^ The survey weights sum to more adults than the expected adult JKN membership, so national patient counts are not reported. Readmission and mortality were described after clustering rather than used as clustering inputs. The denominator comprises all adult membership records, including records of members who died before 2024 or were not active. In the most restricted sensitivity cohort (Table S11, cohort D), the number of HCHN patients fell from 28,606 to 21,894 (23.5% fewer). The HCHN share of weighted measured spending changed less, from 39.6% to 37.4%, whereas the weighted top-5% share of all-adult spending fell from 93.2% to 82.5%. All-adult concentration figures therefore describe adult membership records rather than adults actively covered in 2024. Patients with more frequent healthcare encounters had more opportunities for diagnoses to be recorded. The claims-based definition may therefore underestimate clinical complexity among people who used fewer services, including those who faced barriers to care.

## 5. Conclusion

Hospital and non-capitation primary-care expenditure was concentrated among a small proportion of adult JKN membership records. The highest-cost segment included many adults with recorded CKD. Longitudinal studies could assess whether these patterns persist and identify which admissions may be preventable.

## Data Availability

This study used the 2024 BPJS Kesehatan Regular Sample, a pseudonymised, nationally weighted sample of JKN members. The data are not publicly available and cannot be shared by the authors: access is granted by BPJS Kesehatan on request through its data portal (https://data.bpjs-kesehatan.go.id/bpjs-portal/, accessible from Indonesian IP addresses only) after registration, completion of a data request form and signature of an integrity pact, and BPJS prohibits redistribution of the sample data without its written agreement. All aggregate results produced in this study are contained in the manuscript and the Supplementary Material. The Python analysis code is publicly available at https://github.com/alvinjohanmd-31/HCHN-JKN-2024.

https://data.bpjs-kesehatan.go.id/bpjs-portal/

## Declarations

### Ethics statement

This study used the de-identified (pseudonymised) 2024 BPJS Regular Sample released by BPJS Kesehatan. The dataset contained no direct personal identifiers. Access to and use of the data were subject to BPJS Kesehatan’s data-use requirements. No attempt was made to re-identify individuals. BPJS Kesehatan releases the pseudonymised sample in accordance with Indonesian Law No. 16/1997 on Statistics, Law No. 27/2022 on Personal Data Protection, and its own ethical code guidance.^12^

### Data availability

The sample data are accessible upon request to BPJS through its data portal (https://data.bpjs-kesehatan.go.id/bpjs-portal/), access to which is restricted to internet protocol (IP) addresses within Indonesia. Once registered, individuals complete a data request form and sign an integrity pact. A download link will be automatically sent to the registered email address. BPJS requests that data users do not distribute the sample data to others without written agreement from BPJS.^12^ The Python analysis code (hchn_analysis.py) is available at https://github.com/alvinjohanmd-31/HCHN-JKN-2024; it does not include the individual-level BPJS data.

### Author contributions

Conceptualization: AJ, AN, JT, WD, EDT. Data curation: AJ, VBJ, MHP, WD, JT. Formal analysis: AJ, VBJ, MHP, WD. Investigation: AJ, VBJ, AN. Methodology: AJ, AN. Project administration: AJ, AN, EDT. Software: VBJ, MHP. Supervision: JT, EDT. Visualization: VBJ, MHP. Writing original draft: AJ, MHP, AN. Review & editing: AJ, MHP, AN, JT, WD, EDT.

All authors reviewed and approved the final manuscript and agreed to be accountable for the accuracy and integrity of the work. AJ is the corresponding author.

### Use of AI tools

Claude Opus 5.5 (Anthropic) was used, under the authors’ direction, to write and run the Python analysis code, for English-language editing, and to assist with formatting and internal consistency checks of the manuscript and supplementary material. The authors reviewed all output and take full responsibility for the content.

### Supplementary material

Supplementary Tables S1–S13 are provided in a separate Supplementary Material file.

