## Supplemental Data 1 for "Characterising High-Cost, High-Need Adults in Indonesia’s National Health Insurance Programme: A Nationally Weighted Analysis of 2024 Claims"


#### Methods note

Segments are from the final 15-variable k-prototypes model reported in the main manuscript ($k = 3$ catastrophic segment $n = 2,132$, 7.5% of HCHN; $k = 5$ catastrophic-acute cluster $n = 1,771$, 6.2%). Thirty-day readmission is reported at the patient level among patients with an eligible inpatient discharge (main Section 2.5); readmission and mortality were not clustering inputs. Acute-infection flags were derived from FKRTL primary (FKL18) and admitting (FKL16) diagnoses plus secondary diagnoses (FKL24), mapped to ICD-10 code groups and collapsed to the person level; chronic tuberculosis (A15–A19) was excluded. Infection prevalence across the three $k = 3$ segments was compared with $\chi^2$ tests (Table S6).

Two cost views are reported: patient-attributable (all spending by patients carrying a code — not additive across rows) and disease-attributable (verified cost of encounters where the code is the primary diagnosis — additive as a share of segment spend). Each diagnosis table lists the top 10 primary diagnoses by disease-attributable share of segment spend, followed by an “Others” row so the column sums to 100%. Because cancer is split across many C-codes, in the catastrophic-acute table (Table S8) cancer is shown as one aggregate (C00–C97) at its spending rank; individual sites appear in the footnote.

#### 1. Cohort derivation — how the HCHN group (n = 28,606) is defined

HCHN is the intersection of two operational criteria applied to all adults ($N = 2,057,665$): high-cost = top 5% by annual BPJS-verified cost (threshold Rp 3,105,700/yr), and high-need = ≥2 chronic conditions OR active cancer OR CKD. High-cost identified 102,884 adults and high-need 41,842; their overlap is HCHN (28,606; 1.39% of adults). The derivation is shown graphically in Figure 2 of the main manuscript.

**Table S1. High-cost × high-need 2×2 partition (all adults, N = 2,057,665)**

| | High-need | Not high-need | Total |
| --- | --- | --- | --- |
| High-cost (top 5%) | 28,606 (HCHN) | 74,278 | 102,884 |
| Not high-cost | 13,236 | 1,941,545 | 1,954,781 |

| | High-need | Not high-need | Total |
|---|---|---|---|
| Total | 41,842 | 2,015,823 | 2,057,665 |

*Only 27.8% of the highest-cost adults were also clinically high-need; the need criterion excludes 74,278 high-cost adults without a recorded high-need condition, who may include patients with one-off surgery, trauma, or maternity-related care. Conversely 68.4% of high-need adults were already in the top-5% cost tier.*

**Table S2. Need criterion met within HCHN (n = 28,606)**

| Region of the need-criteria Venn diagram | n |
|---|---|
| ≥2 chronic conditions only | 19,375 |
| ≥2 chronic ∩ CKD | 4,070 |
| ≥2 chronic ∩ cancer | 1,379 |
| All three (chronic ∩ cancer ∩ CKD) | 230 |
| Active cancer only | 2,612 |
| CKD only | 940 |
| Cancer ∩ CKD without ≥2 chronic | 0 |
| Total | 28,606 |

*Totals per criterion: any ≥2 chronic 25,054 · any active cancer 4,221 · any CKD 5,240. Multimorbidity is the dominant entry route (87.6% of HCHN); cancer and CKD add smaller strata.*

#### 2. Catastrophic segment description (k = 3)

Section 2 describes the primary k = 3 catastrophic segment (n = 2,132; 7.5% of HCHN); Section 3 describes the catastrophic-acute cluster from the alternative, exploratory k = 5 solution (n = 1,771; 6.2% of HCHN). The k = 5 solution also identifies a separate dialysis-enriched cluster (n = 1,033; 3.6% of HCHN). Because k = 3 and k = 5 are alternative partitions of the full HCHN cohort, the k = 5 clusters should not be interpreted as direct subdivisions of the k = 3 catastrophic segment. Diagnosis-level percentages are unweighted.

**Table S3. Demographics and utilisation of the catastrophic segment (k = 3)**

| Characteristic | Value |
|---|---|
| Patients, n | 2,132 |
| Age, mean ± SD (years) | 52.6 ± 12.2 |
| Age, median (IQR) | 54 (45–61) |
| Female, n/N (%) | 1,082/2,132 (50.8%) |
| Insurance — PBPU (self-paying) | 41.9% |
| Insurance — PPU (salaried) | 24.6% |
| Insurance — PBI-APBN (subsidised) | 12.4% |
| Insurance — non-worker | 10.7% |
| Insurance — PBI-APBD | 10.4% |
| FKRTL encounters/yr, median (IQR) | 60 (31–105) |
| Inpatient stays/yr, median (IQR) | 4 (2–6) |

| Characteristic | Value |
| --- | --- |
| Patients with ≥1 all-cause readmission within 30 days of an inpatient discharge, n/N (%) | 1,211/1,789 (67.7%) |
| Eligible discharges followed by readmission within 30 days, n/N (%) | 4,548/8,128 (56.0%) |
| Died in 2024, n/N (%) | 412/2,132 (19.3%) |
| Annual cost, median / mean (Rp M) | 88.5 / 90.7 |

##### Table S4. Facility location and type — catastrophic segment (142,345 FKRTL encounters)

| Facility characteristic | % of encounters |
| --- | --- |
| Service level — outpatient (RJTL) | 93.5% |
| Service level — inpatient (RITL) | 6.5% |
| Ownership — Private (Swasta) | 46.6% |
| Ownership — District/city government | 25.6% |
| Ownership — Provincial government | 10.2% |
| Ownership — National/Vertikal (MoH) | 10.0% |
| Ownership — SOE / military / police (combined) | 7.5% |
| Hospital class — B (incl. private equivalent) | 37.0% |
| Hospital class — C (incl. private equivalent) | 35.0% |
| Hospital class — A (incl. private equivalent) | 15.5% |
| Hospital class — D (incl. private equivalent) | 2.9% |
| Military / police hospitals (classes I–IV) | 4.9% |
| Specialised cancer/oncology hospital | 1.0% |
| Other specialised hospitals | 1.1% |
| Hospital class missing | 2.8% |
| Care class, inpatient stays — Class 3 / Class 2 / Class 1 | 53.5% / 16.5% / 30.0% |

*Top provinces of care (faskes): Central Java 16.5%, West Java 14.8%, East Java 13.4%, DKI Jakarta 7.6%, North Sumatra 5.6%, Bali 5.3%, DI Yogyakarta 4.7%, Riau 3.7%. Most encounters occurred in Class B/C hospitals (including private hospitals of equivalent class), were concentrated on Java, and were split between private and district-government providers. Care class is meaningful only for inpatient stays: all outpatient encounters were recorded as Class 3 (100%).*

##### Table S5. Top-10 primary diagnoses by % of catastrophic segment spend

| ICD-10 | Diagnosis | % segment spend | % patients | Median annual cost/pt (Rp M) |
| --- | --- | --- | --- | --- |
| Z49 | Care involving dialysis | 28.9% | 41.5% | 96.1 |
| Z51 | Other medical care (mainly chemotherapy/radiotherapy sessions) | 9.0% | 23.5% | 70.9 |
| N18 | Chronic kidney disease | 7.7% | 35.9% | 95.1 |
| Z09 | Follow-up examination / control visit | 7.0% | 86.1% | 87.7 |
| Z99 | Dependence on enabling machines and devices (Z99.2 renal dialysis) | 5.5% | 9.2% | 92.1 |
| I25 | Chronic ischaemic heart disease | 3.6% | 5.8% | 99.3 |

| ICD-10 | Diagnosis | % segment spend | % patients | Median annual cost/pt (Rp M) |
|---|---|---|---|---|
| I12 | Hypertensive renal disease | 3.2% | 18.4% | 98.9 |
| I21 | Acute myocardial infarction | 1.5% | 4.0% | 94.8 |
| E11 | Type 2 diabetes mellitus | 1.4% | 9.9% | 82.1 |
| Z08 | Follow-up after malignancy | 1.3% | 21.9% | 73.5 |
| Others | Remaining 595 primary codes | 30.9% | — | — |

*Disease-attributable share: verified cost of encounters with the code as primary diagnosis, as a share of segment spending; the top 10 account for 69.1% and the remaining 30.9% is spread across 595 other primary codes. % patients: patients with at least one encounter coded with the diagnosis as primary. Median annual cost/pt: median of all 2024 spending of those patients (patient-attributable; includes every other service). Care involving dialysis is the largest category (Z49.1 extracorporeal dialysis 23.7%, Z49.2 other dialysis 2.8%, Z49.0 preparatory care 2.4%). Z99 consists almost entirely of Z99.2 (dependence on renal dialysis, 5.5%), so dialysis-related codes account for about 34% of segment spending. Z51 consists mainly of chemotherapy (Z51.1, 4.7%) and radiotherapy (Z51.0, 3.9%) sessions; individual cancer sites fall into Others.*

##### Table S6. Acute-infection prevalence by HCHN segment (n = 28,606)

| Acute infection (ICD-10) | Lower-complexity (n = 17,407) | Cardiometabolic (n = 9,067) | Catastrophic (n = 2,132) | p |
|---|---|---|---|---|
| Sepsis / septic shock (A40–A41, R57.2) | 1.9% | 2.1% | 5.0% | <0.001 |
| Pneumonia / LRTI (J12–J18, J69) | 9.2% | 14.2% | 16.7% | <0.001 |
| UTI / pyelonephritis (N39.0, N10, N30) | 5.1% | 5.9% | 7.4% | <0.001 |
| Skin / soft-tissue (L02–L03, A46) | 3.3% | 3.5% | 4.6% | 0.005 |
| Intra-abdominal / GI (A00–A09, K65) | 7.4% | 7.9% | 11.6% | <0.001 |
| CNS infection (G00–G04, A39) | 0.2% | 0.2% | 0.4% | 0.192 |
| Device / procedure-related (T80.2, T82.7, T83.5–6, T85.7) | 0.2% | 0.3% | 2.5% | <0.001 |
| Infective endocarditis (I33, I38) | 0.1% | 0.3% | 0.3% | <0.001 |
| Osteomyelitis (M86) | 0.4% | 0.2% | 0.5% | 0.044 |
| Other infection (A49, B34, B37, B99) | 3.1% | 3.3% | 5.4% | <0.001 |
| Serious infection (sepsis/pneumonia/device) | 10.7% | 15.6% | 20.9% | <0.001 |
| Any acute infection | 25.8% | 30.6% | 38.8% | <0.001 |

*Prevalence rises from the lower-complexity majority to the catastrophic segment across nearly every category. The steepest gradient is device/procedure-related infection (2.5% vs 0.2%). This infection analysis is exploratory; dialysis users were not analysed separately, so device-related infections cannot be attributed to dialysis access. p: $\chi^2$ test (2 degrees of freedom).*

### 3. Catastrophic-acute cluster (k = 5; n = 1,771)

**Table S7. Demographics and utilisation of the catastrophic-acute cluster (k = 5)**

| Characteristic | Value |
| --- | --- |
| Patients, n | 1,771 |
| Age, mean ± SD (years) | 55.2 ± 11.9 |
| Age, median (IQR) | 56 (48–63) |
| Female, n/N (%) | 944/1,771 (53.3%) |
| Insurance — PBPU (self-paying) | 36.8% |
| Insurance — PPU (salaried) | 24.3% |
| Insurance — PBI-APBN (subsidised) | 15.2% |
| Insurance — non-worker | 12.4% |
| Insurance — PBI-APBD | 11.3% |
| FKRTL encounters/yr, median (IQR) | 23 (15–37) |
| Inpatient stays/yr, median (IQR) | 5 (4–7) |
| Patients with ≥1 all-cause readmission within 30 days of an inpatient discharge, n/N (%) | 1,545/1,749 (88.3%) |
| Eligible discharges followed by readmission within 30 days, n/N (%) | 5,630/9,230 (61.0%) |
| Died in 2024, n/N (%) | 549/1,771 (31.0%) |
| Annual cost, median / mean (Rp M) | 58.0 / 67.8 |

**Table S8. Top-10 primary diagnoses by % of segment spend of the catastrophic-acute cluster (k = 5)**

| ICD-10 | Diagnosis | % segment spend | % patients | Median annual cost/pt (Rp M) |
| --- | --- | --- | --- | --- |
| Z51 | Other medical care (mainly chemotherapy/radiotherapy sessions) | 13.1% | 30.9% | 59.5 |
| C00–C97 | Any active cancer (all sites combined) | 11.6% | 31.7% | 59.7 |
| N18 | Chronic kidney disease | 6.5% | 18.6% | 69.3 |
| Z49 | Care involving dialysis | 4.5% | 12.5% | 79.1 |
| Z09 | Follow-up examination / control visit | 4.4% | 90.5% | 57.9 |
| I25 | Chronic ischaemic heart disease | 4.3% | 8.0% | 74.1 |
| I21 | Acute myocardial infarction | 3.3% | 7.2% | 68.4 |
| I12 | Hypertensive renal disease | 3.3% | 11.1% | 74.7 |
| E11 | Type 2 diabetes mellitus | 3.2% | 17.3% | 51.0 |
| I61 | Intracerebral haemorrhage | 2.2% | 2.1% | 102.5 |
| Others | Remaining 551 primary codes | 43.6% | — | — |

*The top 10 (cancer aggregated) account for 56.4% of disease-attributable spend; the remaining 43.6% is spread across 551 other primary codes. Active cancer codes (11.6%) include breast (C50) 1.8%, cervix (C53) 1.0%, colon (C18) 1.0%, lung (C34) 0.8%, rectum (C20) 0.7%, and metastatic disease (C78/C79) 1.0% of segment spending. Z51 consists mainly of chemotherapy (Z51.1, 8.5%) and radiotherapy (Z51.0, 4.3%) sessions; together* *with active cancer codes, oncology-related care accounts for about 24% of segment spending. Acute cardiovascular events are more prominent than in the $k = 3$ segment: intracerebral haemorrhage (I61, 2.2%) does not appear among the $k = 3$ top-10 diagnoses, and myocardial infarction (I21) accounts for a larger share of spending (3.3% vs 1.5% in Table S5).*

On Z09. Z09 is a generic “follow-up / control visit” code applied to almost any recurrent encounter (renal, cardiac, post-treatment), not a marker of non-malignant disease. Its ~90% prevalence in the catastrophic-acute cluster simply means nearly every patient had repeat visits.

#### 4. Interpretation — two distinct high-cost phenotypes

In the primary $k = 3$ solution, care involving dialysis (Z49) is the largest single category of catastrophic-segment spending (28.9%), alongside a smaller oncology footprint. The alternative $k = 5$ solution distinguishes two clinically different high-cost clusters within the full HCHN cohort: a dialysis-enriched cluster with very high cost, repeated encounters during 2024, and low mortality (6.7%), and a catastrophic-acute cluster enriched for cancer and acute illness. In the catastrophic-acute cluster, dialysis contributes a smaller share (Z49 4.5%), oncology-related care accounts for about 24% of spending, and acute cardiovascular events occur alongside frequent inpatient stays, 30-day readmission in 88.3% of patients with an eligible discharge, and 31.0% mortality. These $k = 5$ clusters are not direct subdivisions of the $k = 3$ catastrophic segment.

#### 5. Additional analyses

**Table S9. High-cost adults with and without a recorded high-need condition, and all other adults**

| Group | n (weighted population %) | Spend %, unweighted / weighted | Annual cost, mean (median), Rp M | Age, mean / female % | Readmission, n/N (%) | Died 2024, n/N (%) |
|---|---|---|---|---|---|---|
| HCHN | 28,606 (1.04) | 40.5 / 39.6 | 18.93 (9.30) | 58.3 / 52.4 | 5,495/20,493 (26.8%) | 3,728/28,606 (13.0%) |
| High-cost, no recorded high-need | 74,278 (2.74) | 46.4 / 47.2 | 8.35 (6.02) | 43.2 / 64.3 | 5,526/57,317 (9.6%) | 2,516/74,278 (3.4%) |
| Outside top 5% | 1,954,781 (96.22) | 13.0 / 13.2 | 0.09 (0.00) | 43.1 / 49.2 | 15/22,744 (0.1%) | 16,887/1,954,781 (0.9%) |

*Unweighted counts and means unless stated. Readmission among patients with an eligible inpatient discharge. Absence of a recorded high-need diagnosis does not establish absence of clinical need.*

##### Table S10. Candidate numbers of clusters (k = 2–8), final 15-variable model

| k | Objective | Calinski-Harabasz (k-prototypes distance) | Silhouette (k-prototypes distance) | Calinski-Harabasz (Euclidean) | Silhouette (Euclidean) | Smallest cluster, n |
|---|---|---|---|---|---|---|
| 2 | 135,701.5 | 8,317.8 | 0.501 | 7,177.8 | 0.466 | 2,513 |
| 3 | 115,935.9 | 7,426.6 | 0.194 | 6,475.8 | 0.175 | 2,132 |
| 4 | 102,577.0 | 6,869.3 | 0.170 | 5,870.2 | 0.146 | 1,938 |
| 5 | 92,225.4 | 6,655.4 | 0.178 | 5,553.9 | 0.153 | 1,033 |
| 6 | 86,986.1 | 5,870.5 | 0.133 | 4,932.5 | 0.118 | 1,023 |
| 7 | 82,275.3 | 5,509.3 | 0.138 | 4,552.7 | 0.121 | 591 |
| 8 | 78,720.0 | 5,160.7 | 0.139 | 4,219.1 | 0.121 | 599 |

*Best of 20 random starts per k (final k = 3 and k = 5 solutions: best of 100 and 200 starts). Silhouette on a random subsample of 6,000 patients. The Euclidean metric (z-scored continuous variables plus 0/1 binary indicators) is reported for comparison with the original analysis.*

##### Table S11. Sensitivity of concentration and HCHN estimates to the membership denominator

| Measure | A. All adult records (primary analysis) | B. Excl. died before 2024 | C. B, excl. duplicate records | D. 2024 members |
|---|---|---|---|---|
| Adults, n | 2,057,665 | 1,985,515 | 1,916,332 | 1,340,771 |
| Weight sum, million | 246.2 | 238.5 | 228.4 | 156.7 |
| Zero cost, % (unweighted / weighted) | 86.4 / 89.8 | 85.9 / 89.5 | 85.4 / 89.0 | 79.1 / 84.0 |
| Top-5% share, % (unweighted / weighted) | 87.0 / 93.2 | 86.1 / 92.6 | 85.2 / 91.6 | 75.7 / 82.5 |
| Gini (weighted) | 0.969 | 0.968 | 0.966 | 0.951 |
| High-cost threshold, Rp | 3,105,700 | 3,282,900 | 3,469,200 | 5,382,400 |
| HCHN, n | 28,606 | 28,050 | 27,477 | 21,894 |
| HCHN weighted prevalence, % | 1.04 | 1.05 | 1.08 | 1.24 |
| HCHN share of spend, % (unweighted / weighted) | 40.5 / 39.6 | 40.4 / 39.5 | 40.3 / 39.3 | 38.4 / 37.4 |

*A is the analysis cohort reported in the main text. B excludes adults with a recorded death before 2024. C additionally excludes members whose status was "non-active due to duplicate data". D restricts C to members with active status, a death in 2024, or any recorded use in 2024. The high-cost threshold is recomputed as the top 5% of each cohort.*

##### Table S12. Cluster-wise bootstrap stability (B = 500), final 15-variable model

| Solution | Cluster | n | Mean Jaccard | Median Jaccard | Dissolved ($J < 0.5$) | Recovered ($J \geq 0.75$) |
|---|---|---|---|---|---|---|
| k = 3 | Lower-complexity | 17,407 | 0.891 | 0.997 | 0 | 379 |
| k = 3 | Cardiometabolic | 9,067 | 0.877 | 0.994 | 28 | 379 |
| k = 3 | Catastrophic | 2,132 | 0.964 | 0.978 | 0 | 500 |
| k = 5 | Elderly lower-complexity | 10,620 | 0.942 | 0.981 | 0 | 478 |

| Solution | Cluster | n | Mean Jaccard | Median Jaccard | Dissolved (J < 0.5) | Recovered (J ≥ 0.75) |
|---|---|---|---|---|---|---|
| k = 5 | Cardiometabolic multimorbid | 7,867 | 0.948 | 0.978 | 19 | 477 |
| k = 5 | Younger, cancer-enriched | 7,315 | 0.917 | 0.977 | 8 | 480 |
| k = 5 | Catastrophic-acute | 1,771 | 0.903 | 0.937 | 20 | 480 |
| k = 5 | Dialysis-enriched | 1,033 | 0.949 | 0.969 | 0 | 480 |

*Jaccard similarity between each original cluster, restricted to the patients drawn into the resample, and its most similar cluster in the resampled solution (3 random starts per resample).*

##### Table S13. Sensitivity to including readmission and mortality as clustering inputs (k = 3)

| Final 15-variable model ↓ / original 17-variable model → | Cardiometabolic | Catastrophic | Lower-complexity |
|---|---|---|---|
| Cardiometabolic | 8,512 | 1 | 554 |
| Catastrophic | 7 | 2,123 | 2 |
| Lower-complexity | 80 | 44 | 17,283 |

*Cells: patients. ARI between the 17- and 15-variable models: 0.915 (k = 3) and 0.784 (k = 5); between the 15-variable model and a 17-variable model using the corrected readmission definition: 0.994 (k = 3) and 0.972 (k = 5).*
